# Clinical Management and Outcomes of Molecular Antibody-Mediated Rejection Detected by Intragraft Transcriptomic Profiling in Heart Transplant Patients

**DOI:** 10.64898/2026.12.03.26369608

**Authors:** Jennifer Chak, Florin Vaida, Li Lei, Adnan Khan, Nicholas Wettersten, Quan M. Bui, Grace Lin, Gerald P. Morris, Marcus Anthony Urey, Paul J. Kim

## Abstract

**Introduction:** Intragraft transcriptomic profiling (IGTP) was introduced to sensitively detect antibody-mediated rejection (ABMR or AMR) in heart transplant (HTx) patients. However, its longitudinal description, associated clinical outcomes, and clinician utilization remain undercharacterized.

**Methods:** The authors retrospectively analyzed 47 for-cause IGTP tests in 35 HTx patients at a single center. The primary objective was to evaluate whether IGTP-defined molecular ABMR predicted the primary composite outcome of cardiac allograft dysfunction, all-cause death, or retransplantation. Secondary analyses examined associations of IGTP-defined molecular ABMR with donor-specific antibody (DSA), donor-derived cell-free DNA (dd-cfDNA), blood gene-expression profiling (GEP), and pathologic AMR (pAMR) as defined by the International Society for Heart and Lung Transplantation.

**Results:** IGTP testing identified molecular ABMR in 11 patients and no rejection or injury (NRI) in 24 patients. Median follow-up was 2.7 years. Molecular ABMR was significantly associated with DSA positivity (p = 0.023), dd-cfDNA positivity (p = 0.002), and the combined pAMR+/DSA+ class (p = 0.003), but not the primary outcome (HR 0.81; 95% CI, 0.23 - 2.91; p = 0.748). Among 6 treated patients, none showed resolution of molecular ABMR. Consequently, clinicians relied on clinical assessment, cardiac allograft dysfunction evaluation, DSA, dd-cfDNA, and GEP testing to guide longitudinal management.

**Conclusion:** In this single-center HTx cohort undergoing for-cause IGTP testing, most patients remained free from the primary outcome even as molecular ABMR did not resolve among both treated and untreated patients. However, IGTP testing may identify the high-risk pAMR+/DSA+ class, and this relationship should be further explored.

**Practitioner Points:** *Point 1:* Molecular antibody-mediated rejection was significantly associated with donor-specific antibody positivity, donor-derived cell-free DNA positivity, and the combined pathologic antibody-mediated rejection with positive donor-specific antibody class.

*Point 2:* Molecular antibody-mediated rejection was not associated with the primary composite outcome of cardiac allograft dysfunction, all-cause death, or retransplantation.

*Point 3:* Because molecular antibody-mediated rejection did not resolve among both treated and untreated patients, clinicians pragmatically relied on clinical assessment and blood biomarker testing to guide longitudinal management.

## Introduction

Antibody-mediated rejection (ABMR, also referred to as AMR) is an important cause of graft injury after heart transplantation (HTx). ABMR diagnosis currently requires an endomyocardial biopsy (EMB) with histologic and immunopathologic assessment using the International Society for Heart and Lung Transplantation (ISHLT) grading scheme that provides pathologic AMR (pAMR) grades.^17^ However, recent studies have suggested redefining ABMR with molecular tissue assay testing due to concerns for low sensitivity with histopathologic assessment alone.^18,19^

The Molecular Microscope® Diagnostic System (MMDx) has emerged as a potential complementary diagnostic assay for ABMR that uses microarray-based intragraft transcriptomic profiling (IGTP) to characterize molecular rejection and injury states.^20,21^ Initially developed in kidney transplantation and later adapted for HTx, IGTP testing measures messenger RNA patterns associated with ABMR, T cell-mediated rejection (TCMR), and parenchymal injury.^20,21^ Previous studies have demonstrated that IGTP identifies additional molecular ABMR cases that are pAMR-negative.^6,22^.

Although IGTP testing is increasingly used in HTx, data describing clinical outcomes and longitudinal clinical management remain limited, particularly in the context of discordant molecular ABMR and pAMR findings.^23^ In this study, we compared HTx recipients with IGTP-defined molecular ABMR to those with no rejection or injury (NRI) to evaluate associations with clinical outcomes, contemporary diagnostic testing, and clinician-led management.

## Materials and Methods

### Data Sharing

The data that support the findings of this manuscript are openly available in Mendeley Data (doi:10.17632/gwsxb2vbkn.4).

### Study Design

Consecutive HTx patients who were 18 years of age or older and underwent IGTP tests between January 2023 to January 2025 at the University of California, San Diego Health (UCSD Health) were retrospectively reviewed. The authors (JC and PJK) extracted patient data and clinical outcomes from the electronic medical record. All available IGTP test results were reviewed, including repeated tests in the same patient. Approval was provided by the UCSD Health Office of IRB Administration (No. 805675). This study adheres to the principles of the Declaration of Helsinki formulated by the World Medical Association and the US Federal Policy for the Protection of Human Subjects.

## Definitions and Outcomes

IGTP testing refers to MMDx testing of EMB samples. MMDx categorical diagnostic signouts,^24,25^ global molecular activity score (1 - probability of No Rejection or Injury), and archetype scores were determined from the formal reports.^4,23,24^ To acknowledge all molecular ABMR activity, cases classified as mixed rejection (ABMR and TCMR) or possible ABMR were grouped under molecular ABMR.^22^ Repeat IGTP testing was performed at the discretion of the treating physician.

Donor-specific antibodies (DSA) testing at our institution has been previously described.^26,27^ Briefly, anti-HLA testing was performed using single-antigen bead LABScreen HLA Class I and II assays (One Lambda, Canoga Park, CA) on LabScan 100 and FlexMap 3D (Luminex, Austin, TX) instruments. Data were analyzed using HLA Fusion software (One Lambda). Antibodies with normalized mean fluorescence intensity values > 3,000 were identified as positive. DSA were identified by comparison of antibody testing results to donor HLA typing. Donor-derived cell-free DNA (dd-cfDNA) and blood gene-expression profiling (GEP) testing utilized the CareDx HeartCare® platform.^28^ We defined dd-cfDNA fraction greater than or equal to 0.20% to be positive and restricted analyses to dd-cfDNA results obtained more than 28 days after HTx, as previously described.^27–29^ GEP testing was considered positive if the score was ≥ 30 between 2 and 6 months post-HTx or ≥ 34 after 6 months post-HTx.^30^ For this study, abnormal biomarkers were defined as molecular ABMR identified by IGTP testing and positive DSA, dd-cfDNA, and GEP results. Associated results for dd-cfDNA and blood GEP testing were considered paired with an IGTP test if performed on the same day or up to 14 days prior to the EMB.^26^ Concurrent DSA positivity and graft dysfunction were defined as occurring within a month of IGTP testing.^27^

The typical EMB surveillance protocol at UCSD Health has been previously described.^31^ For-cause EMB refers to an EMB performed for clinical suspicion of rejection, which includes: signs or symptoms of congestive heart failure, cardiac allograft dysfunction (left ventricular ejection fraction < 50%), new arrhythmias, repeat EMB requested to confirm the resolution of a recent episode of acute rejection, positive DSA, and positive dd-cfDNA. For this study, 1 to 2 EMB samples were sent for IGTP testing,^22^ while separate EMB samples obtained during the same procedure were independently reviewed by a panel of at least three cardiothoracic pathologists^28^ who were blinded to MMDx results. Rejection on EMB histology was categorized as acute cellular rejection (grade ≥ 2R) or histologic ABMR (pAMR grade ≥ 1).^28^ Similar to our classification for molecular ABMR, histologic mixed rejection (acute cellular rejection grade ≥ 2R and pAMR grade ≥ 1) was categorized as histologic ABMR.^22^

Immunomodulatory treatment refers to a significant intensification in a subject’s regimen, defined as the initiation of, or increase to, any of the following interventions: corticosteroids at a prednisone equivalent of ≥ 40 mg/day, intravenous immune globulin, plasmapheresis, or targeted biologic therapies (e.g., anti-thymocyte globulin, anti-CD20 antibodies, selective T-cell costimulation blockers, and interleukin antagonists). Treatment changes and their duration were decided by each patient’s treating physician.

The primary outcome was a composite endpoint of future cardiac allograft dysfunction, all-cause death, and cardiac retransplantation. Cause of death was adjudicated by four experienced HTx cardiologists (NW, QMB, MAU, and PJK). Secondary analyses examined associations of molecular ABMR with DSA, dd-cfDNA, blood GEP, pAMR, combined pAMR/DSA classes, treated infections, right heart catheterization hemodynamics, future acute cellular rejection, and future cardiac allograft vasculopathy (CAV) grade 2 or greater.

## Statistical analysis

Demographic and clinical variables were analyzed with standard statistics for continuous and count variables as previously described.^31^ To evaluate associations between molecular ABMR and clinical, hemodynamic, biomarker, and pathologic variables while accounting for within-patient clustering from repeated IGTP testing and mitigating small-sample bias, we fitted Firth penalized logistic regression models and derived 95% CIs and two-sided p-values via patient-level cluster bootstrapping with 10,000 replicates. Models assessing cardiac allograft dysfunction, right heart catheterization measurements, and testing indications were additionally adjusted for time from HTx. Because only two patients had repeated paired dd-cfDNA and IGTP assessments, analyses of dd-cfDNA and IGTP results were restricted to each patient’s first post-HTx paired evaluation to avoid within-patient clustering. The association between positive first-draw dd-cfDNA and molecular ABMR was evaluated using Fisher’s exact test, with odds ratios and penalized profile 95% confidence intervals estimated from the Firth model. In an exploratory patient-level analysis, patients were classified by whether they ever developed molecular ABMR, yielding one observation per patient. Firth logistic regression models evaluated associations between molecular ABMR and combined pAMR/DSA classes across three testing windows (anytime, within 1 year of testing, and concurrent at testing), with the pAMR-/DSA- class serving as the reference category. Time-varying Cox proportional hazards models, with follow-up starting at each patient’s first IGTP test, were used to evaluate the association of molecular ABMR or the global molecular activity score with the primary composite outcome. In a secondary time-to-event analysis, pAMR/DSA class from HTx was modeled as a time-dependent covariate for the primary composite outcome, to allow for different risks for different pAMR/DSA classes throughout the follow-up. The proportional hazards assumption was evaluated using Schoenfeld residual tests and time-by-covariate interaction terms. Analysis was conducted in R (R Core Team, 2026). P < 0.05 was considered significant.

The authors acknowledge the use of GPT-5 and Gemini (accessed November 2026) to assist with R coding and grammar correction and editing; all code, statistical outputs, and AI-assisted text were reviewed, revised, and verified by the authors.

## Results

### Characteristics of the Study Population

A total of 53 IGTP tests were performed in 39 HTx patients. After excluding test results of TCMR only (n = 6), the final analytic cohort consisted of 47 tests from 35 patients with molecular diagnoses of ABMR or NRI.

Characteristics of the study population are summarized in **Table 1**. The majority of patients were male (54.3%) and non-Hispanic White (40.0%), with a median age of 64 years (IQR, 55-70). Patients were followed for a median of 2.69 years (IQR: 2.48–2.92 years) from IGTP testing for a total of 90.1 person-years for the overall cohort.

**Table 1.**
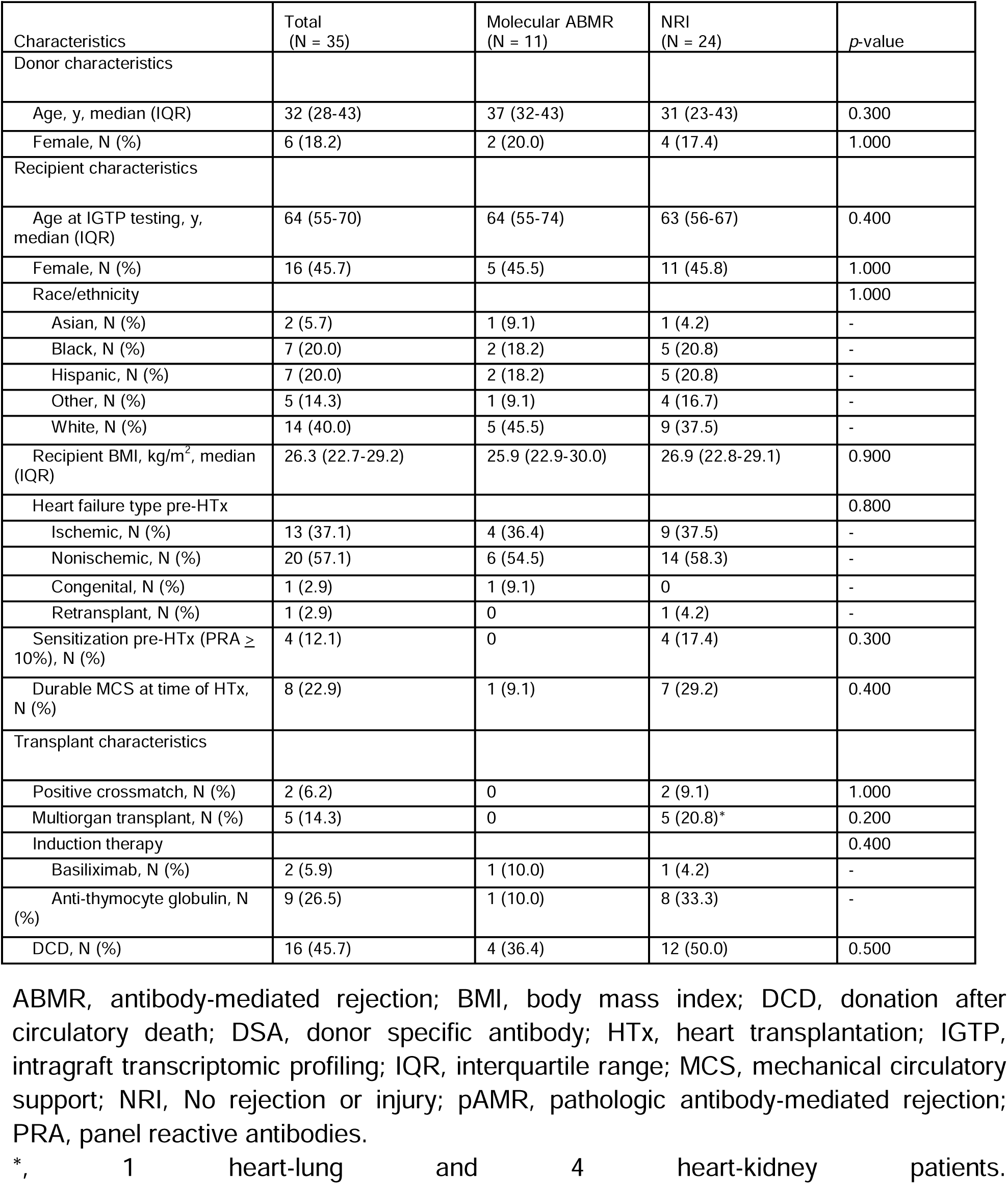
Patient Characteristics by IGTP Cohorts.

| Characteristics | Total<br>(N = 35) | Molecular ABMR<br>(N = 11) | NRI<br>(N = 24) | *p*-value |
|---|---|---|---|---|
| Donor characteristics |  |  |  |  |
| Age, y, median (IQR) | 32 (28-43) | 37 (32-43) | 31 (23-43) | 0.300 |
| Female, N (%) | 6 (18.2) | 2 (20.0) | 4 (17.4) | 1.000 |
| Recipient characteristics |  |  |  |  |
| Age at IGTP testing, y, median (IQR) | 64 (55-70) | 64 (55-74) | 63 (56-67) | 0.400 |
| Female, N (%) | 16 (45.7) | 5 (45.5) | 11 (45.8) | 1.000 |
| Race/ethnicity |  |  |  | 1.000 |
| Asian, N (%) | 2 (5.7) | 1 (9.1) | 1 (4.2) | - |
| Black, N (%) | 7 (20.0) | 2 (18.2) | 5 (20.8) | - |
| Hispanic, N (%) | 7 (20.0) | 2 (18.2) | 5 (20.8) | - |
| Other, N (%) | 5 (14.3) | 1 (9.1) | 4 (16.7) | - |
| White, N (%) | 14 (40.0) | 5 (45.5) | 9 (37.5) | - |
| Recipient BMI, kg/m<sup>2</sup>, median (IQR) | 26.3 (22.7-29.2) | 25.9 (22.9-30.0) | 26.9 (22.8-29.1) | 0.900 |
| Heart failure type pre-HTx |  |  |  | 0.800 |
| Ischemic, N (%) | 13 (37.1) | 4 (36.4) | 9 (37.5) | - |
| Nonischemic, N (%) | 20 (57.1) | 6 (54.5) | 14 (58.3) | - |
| Congenital, N (%) | 1 (2.9) | 1 (9.1) | 0 | - |
| Retransplant, N (%) | 1 (2.9) | 0 | 1 (4.2) | - |
| Sensitization pre-HTx (PRA ≥ 10%), N (%) | 4 (12.1) | 0 | 4 (17.4) | 0.300 |
| Durable MCS at time of HTx, N (%) | 8 (22.9) | 1 (9.1) | 7 (29.2) | 0.400 |
| Transplant characteristics |  |  |  |  |
| Positive crossmatch, N (%) | 2 (6.2) | 0 | 2 (9.1) | 1.000 |
| Multiorgan transplant, N (%) | 5 (14.3) | 0 | 5 (20.8)* | 0.200 |
| Induction therapy |  |  |  | 0.400 |
| Basiliximab, N (%) | 2 (5.9) | 1 (10.0) | 1 (4.2) | - |
| Anti-thymocyte globulin, N (%) | 9 (26.5) | 1 (10.0) | 8 (33.3) | - |
| DCD, N (%) | 16 (45.7) | 4 (36.4) | 12 (50.0) | 0.500 |

ABMR, antibody-mediated rejection; BMI, body mass index; DCD, donation after circulatory death; DSA, donor specific antibody; HTx, heart transplantation; IGTP, intragraft transcriptomic profiling; IQR, interquartile range; MCS, mechanical circulatory support; NRI, No rejection or injury; pAMR, pathologic antibody-mediated rejection; PRA, panel reactive antibodies.
\*, 1 heart-lung and 4 heart-kidney patients.

Baseline recipient and donor characteristics did not significantly differ by molecular ABMR detected by IGTP testing. Patients with molecular ABMR showed a trend toward more frequent history of DSA positivity (OR 5.06; 95% CI, 0.90 - 37.99; p = 0.065) as well as concurrent DSA positivity at the time of initial IGTP testing (OR 4.34; 95% CI, 0.76 - 27.86; p = 0.062). IGTP testing occurred significantly later post-HTx among patients with a history of DSA positivity than among those without (median: 58.2 vs. 14.3 weeks; p = 0.013). IGTP testing was also performed significantly later post-HTx in the molecular ABMR compared to the NRI cohort (median: 97.0 vs. 13.9 weeks; p < 0.001).

### Indications for IGTP Testing

For the overall cohort, primary indications for IGTP testing included positive biomarkers (53.2%, n = 25; defined as prior positive IGTP, positive DSA, positive dd-cfDNA, or positive GEP testing), cardiac allograft dysfunction (23.4%, n = 11), and previously abnormal EMB pathology (19.1%, n = 9). Because some evaluations involved more than one indication, these categories were not mutually exclusive. Notably, biomarker indications were significantly more frequent in the molecular ABMR cohort than in the NRI cohort (**Table 2**; 90.5% vs. 23.1%; p = 0.006). Within the molecular ABMR cohort, these biomarker indications were primarily driven by dd-cfDNA positivity (42.9%, n = 9), follow-up for a previous molecular ABMR result (38.1%, n = 8), or both (4.8%, n = 1). Consequently, patients in the molecular ABMR cohort underwent significantly more repeat IGTP tests than those in the NRI cohort (2 vs. 1 median tests; p = 0.001). In contrast, the most common indications in the NRI cohort were cardiac allograft dysfunction (34.6%, n = 9; **Figure S2**) and a previously abnormal EMB on pathologic review (34.6%; eosinophils in prior EMB, n = 4; prior pAMR, n = 4; giant cells, n = 1). Of note, ordering IGTP for graft dysfunction by the treating physician did not always align with our study definition of cardiac allograft dysfunction (left ventricular ejection fraction < 50%). Signs or symptoms concerning for rejection were an uncommon indication for IGTP testing, occurring in only 1 (3.8%) sample within the NRI cohort.

**Table 2.**
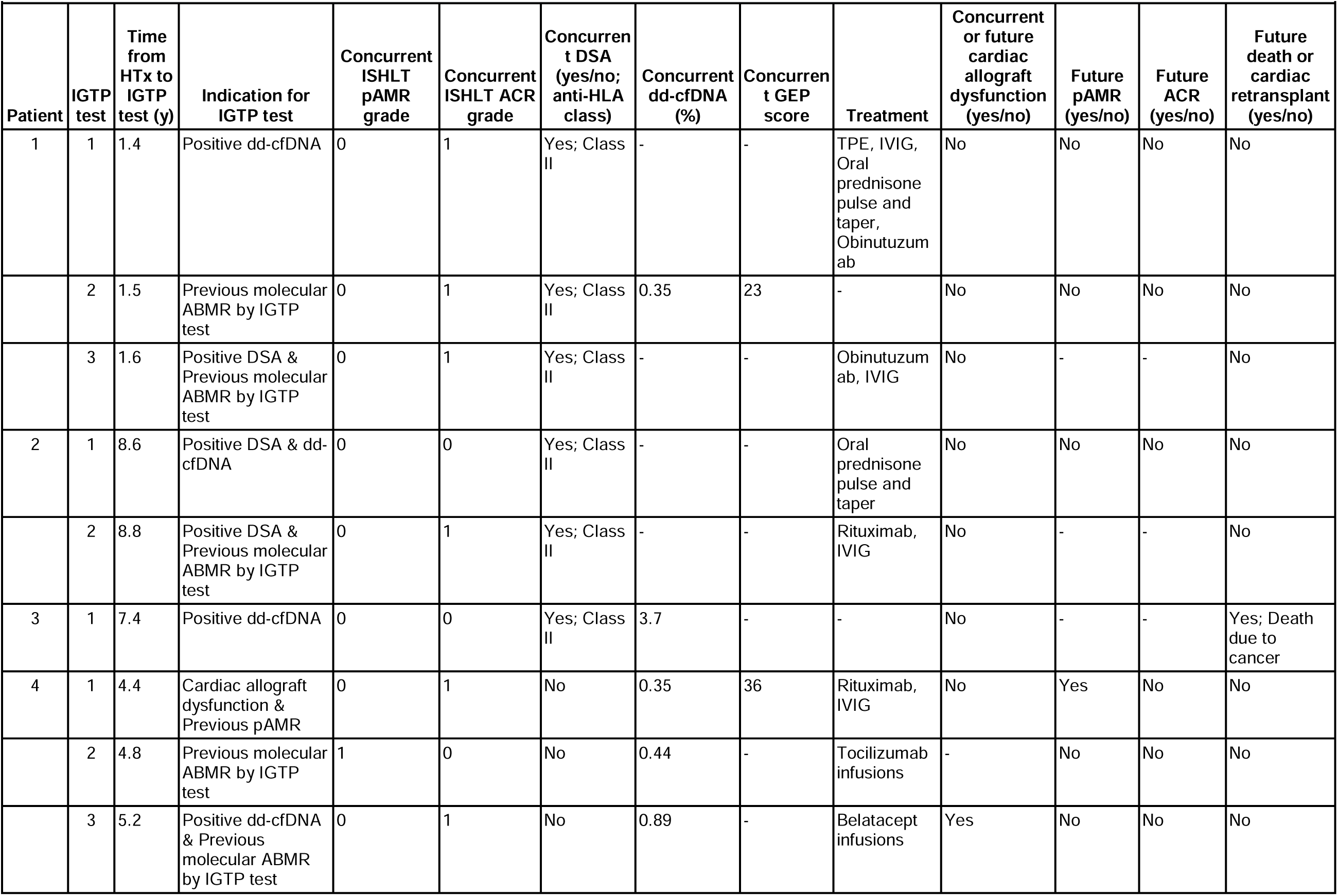
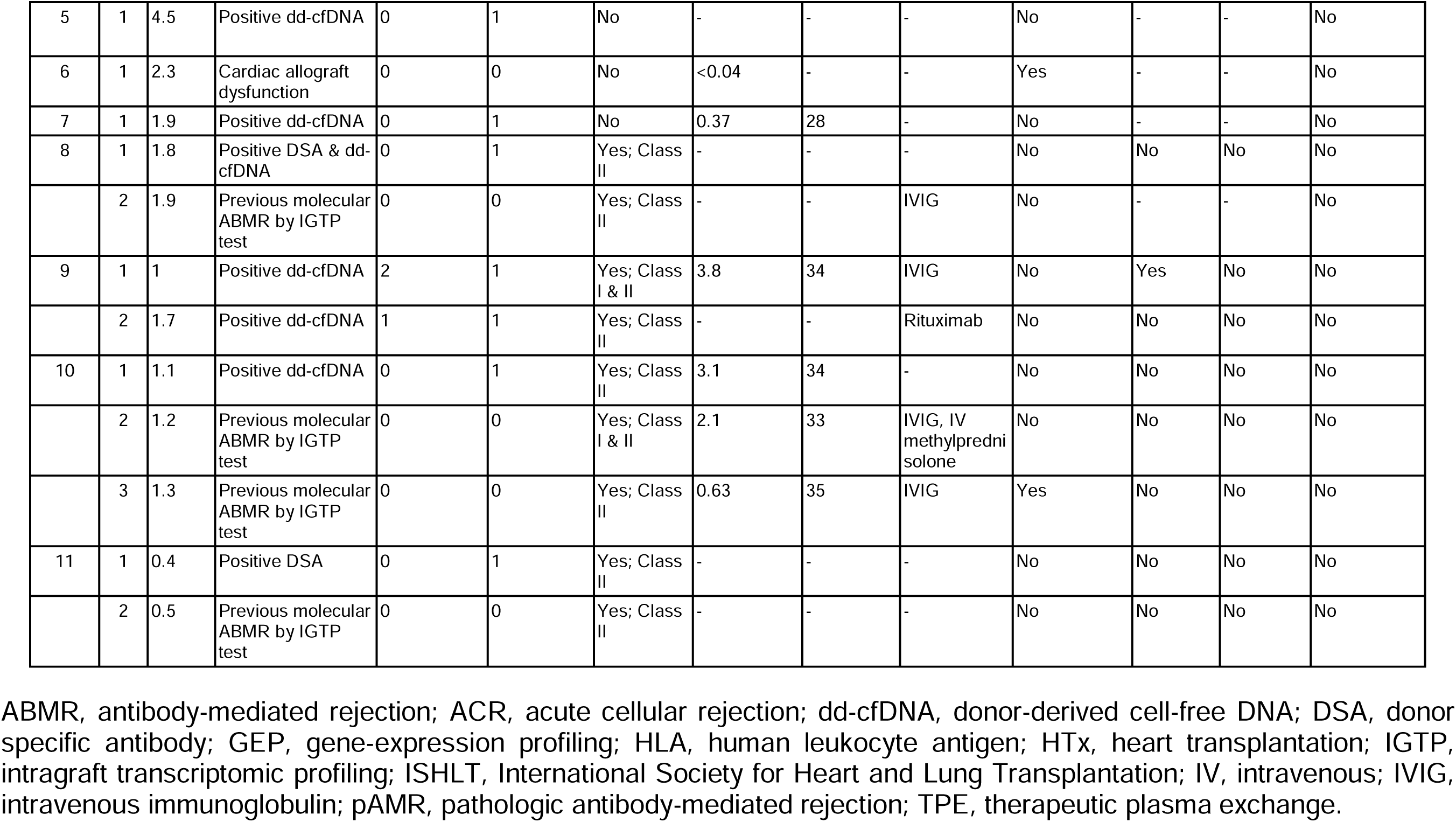
Management and outcomes for IGTP tests categorized as molecular ABMR.

### Differences in Immunosuppression and Hemodynamics

At the time of each IGTP testing, all assessments in the molecular ABMR cohort were preceded by sirolimus use compared to 46.2% (n = 12) of evaluations in the NRI cohort. The indication for sirolimus was commonly to mitigate calcineurin inhibitor-related adverse effects (43.5%, n = 10). In two (16.7%) NRI patients, it was initiated for pAMR-related immunosuppressive regimen adjustments. Calcineurin inhibitor therapy preceded 97.9% (n = 46) of evaluations across both cohorts. Although prednisone use at the time of IGTP testing was comparable between the molecular ABMR and NRI cohorts (80.8% vs. 66.7%), the underlying indications differed: continued prednisone use in the molecular ABMR cohort was driven primarily by prior positive IGTP, DSA, or pAMR results (92.9%, n = 13), whereas use in the NRI cohort reflected a standard taper within the first 6 months of HTx (85.7%, n = 18). We observed no significant difference for mean right atrial pressure (OR 0.86; 95% CI, 0.62 - 1.35; p = 0.561), mean pulmonary artery pressure (OR 0.95; 95% CI, 0.73 - 1.14; p = 0.602), mean pulmonary capillary wedge pressure (OR 0.96; 95% CI, 0.76 - 1.13; p = 0.694), and cardiac index (OR 1.16; 95% CI, 0.22 - 1.11; p = 0.725) between the molecular ABMR and NRI cohorts.

### Association of Molecular ABMR with Biomarkers, Histopathology, and Graft Dysfunction

We found that concurrent DSA positivity (OR 6.20; 95% CI, 1.34 - 47.10; p = 0.023) was associated with molecular ABMR detected by IGTP testing. Among 17 patients with first-draw paired assessments, concurrent dd-cfDNA positivity was also significantly associated with molecular ABMR (OR 27.44; 95% CI, 3.01 - 509.27; p = 0.002). In contrast, concurrent pAMR positivity (OR 3.22; 95% CI, 0.32 - 23.06; p = 0.277) and cardiac allograft dysfunction (OR 0.31; 95% CI, 0.01 - 3.15; p = 0.392) were not significantly associated. Although formal group comparison was precluded by limited blood GEP testing in the NRI cohort (1 positive test), 4 of 7 concurrent GEP tests were positive in the molecular ABMR cohort (**Table 2**).

### Association of Molecular ABMR with pAMR/DSA Class

In an exploratory analysis evaluating combined pAMR/DSA classes across testing windows, with the pAMR-/DSA- class as the reference, concurrent testing revealed no statistically significant association with molecular ABMR for any individual pAMR/DSA class (OR 11.00; 95% CI, 0.50 - 1725.00; p = 0.127; **Table S1**). However, when expanding the assessment window to include pAMR/DSA tests within 1 year of index IGTP, a trend toward positive association emerged for the pAMR+/DSA+ class (OR 7.00; 95% CI, 0.90 - 70.20; p = 0.063; **Figure S1**). When evaluating all pAMR and DSA results at any time post-HTx, the pAMR+/DSA+ class showed a significant association with molecular ABMR (OR 19.93; 95% CI, 2.62 - 275.59; p = 0.003), whereas the pAMR-/DSA+ class remained non-significant across all timeframes. Review of individual timelines for molecular ABMR patients with discordant concurrent and highest post-HTx pAMR/DSA classifications revealed that two patients were treated for pAMR+/DSA+ episodes 3 to 6 months prior to IGTP testing (Patients 3 and 11; **Figure 1** and **Table S2**), two patients received remote treatment for pAMR+/DSA+ rejection 1 to 4 years prior (Patients 5 and 7), and Patient 4 developed pAMR and DSA positivity 6 and 16 months following index IGTP, respectively. Compared with the pAMR-/DSA- reference class, the pAMR+/DSA+ class was not significantly associated with the primary composite outcome (OR 1.53; 95% CI, 0.39 - 5.96; p = 0.543).

**Figure 1.**
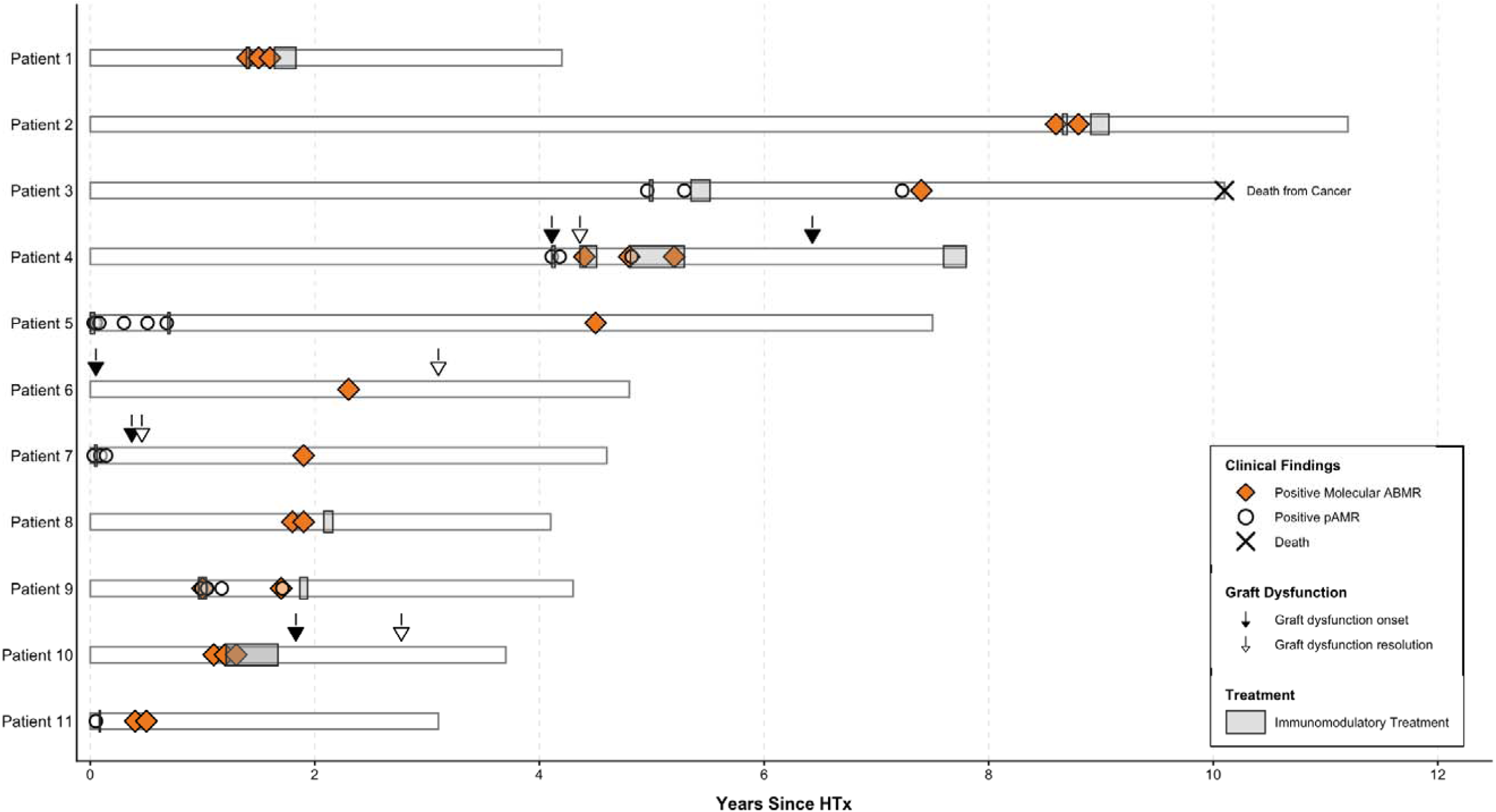
Swimmer Plot of Molecular ABMR Patients Identified by IGTP Testing. Cardiac allograft dysfunction (LVEF < 50%) occurred in 3 patients (Patients 4, 6, and 10) concurrently with or during follow-up after initial IGTP testing. Allograft dysfunction subsequently resolved in 2 of these patients (Patients 6 and 10). Additionally, Patient 7 demonstrated both the onset and resolution of cardiac allograft dysfunction after testing positive for pAMR, but prior to the detection of molecular ABMR. One patient (Patient 3) died from cancer during follow-up. Six patients (Patients 1, 2, 4, 8, 9, and 10) received immunomodulatory treatment for molecular ABMR. Despite this, no patient demonstrated resolution of molecular ABMR after the initial detection by IGTP testing. Horizontal bars represent individual patient follow-up durations, with symbols denoting treatment episodes, clinical events, and cardiac allograft dysfunction. Abbreviations: ABMR, antibody-mediated rejection; HTx, heart transplantation; IGTP, intragraft transcriptomic profiling; LVEF, left ventricular ejection fraction; pAMR, pathologic antibody-mediated rejection.

### Clinical Outcomes in Molecular ABMR versus NRI Cohorts

We observed no significant difference in the primary composite outcome between the molecular ABMR and NRI cohorts (HR 0.81; 95% CI, 0.23 - 2.91; p = 0.748; **Figure 2A**). In the overall cohort, four patients (11.4%) died during the follow-up period, with 100% concordance among the four adjudicators for the causes of death. One death in the molecular ABMR cohort was attributed to cancer. In the NRI cohort, one patient died from primary graft dysfunction, and two died from non-cardiac causes (chronic lung allograft dysfunction in a heart-lung transplant recipient and cancer in another). All deceased patients had a global molecular activity score less than 0.6. Furthermore, future CAV incidence did not differ significantly between the cohorts (HR 3.34; 95% CI, 0.28 - 39.16; p = 0.337), and no future acute cellular rejection events occurred after IGTP testing in the overall cohort.

**Figure 2.**
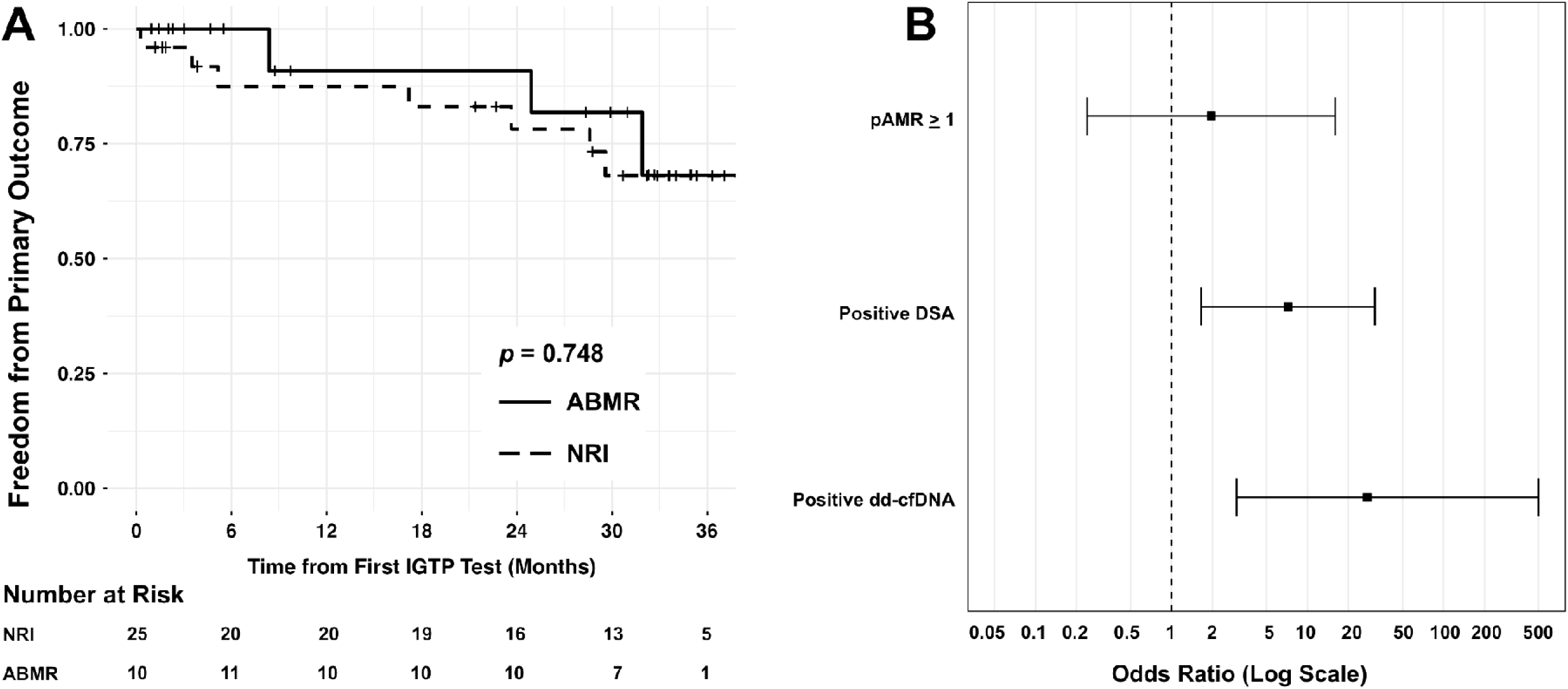
Time-to-event analysis of Molecular ABMR with the Primary Outcome and Associations with pAMR, DSA, and dd-cfDNA. **(A)** Simon-Makuch curves show freedom from the primary composite outcome (future cardiac allograft dysfunction with LVEF < 50%, all-cause death, or cardiac retransplantation) from the first IGTP test, stratified by molecular ABMR status modeled as a time-varying covariate. In a time-varying Cox proportional hazards model, freedom from the primary outcome did not differ significantly between ABMR and NRI cohorts (p = 0.748). **(B)** Forest plot shows odds ratios and 95% confidence intervals for associations between molecular ABMR and concurrent or future pAMR (grade ≥1), concurrent or future positive DSA, and positive first-draw dd-cfDNA (greater than 0.20%). Molecular ABMR was significantly associated with positive DSA (p = 0.009) and positive first-draw dd-cfDNA (p = 0.004), whereas its association with pAMR (p = 0.530) was not statistically significant. Firth penalized logistic regression was applied to repeated-measure associations with pAMR and DSA using patient-level cluster resampling with 10,000 replicates to derive 95% confidence intervals and two-sided p-values, and fitted directly in independent patient-level analyses for first-draw dd-cfDNA. Abbreviations: ABMR, antibody-mediated rejection; dd-cfDNA, donor-derived cell-free DNA; DSA, donor-specific antibody; HTx, heart transplantation; IGTP, intragraft transcriptomic profiling; LVEF, left ventricular ejection fraction; NRI, no rejection or injury; pAMR, pathologic antibody-mediated rejection.

We also evaluated whether molecular ABMR was associated with events occurring either concurrently or during follow-up for DSA, pAMR, and cardiac allograft dysfunction. Defining DSA positivity to include both concurrent or future events continued to demonstrate a significant association (OR 7.20; 95% CI, 1.65 - 31.36; p = 0.009; **Figure 2B**). We found no significant association with concurrent or future pAMR (OR 1.96; 95% CI, 0.24 - 15.97; p = 0.530) or cardiac allograft dysfunction (OR 0.26; 95% CI, 0.04 - 1.95; p = 0.166). Similarly, the global molecular activity score was not significantly associated with concurrent or future pAMR (OR 0.55; 95% CI, 0.01 - 37.80; p = 0.781) or cardiac allograft dysfunction (OR 0.86; 95% CI, 0.19 - 3.82; p = 0.819). Two molecular ABMR patients (Patients 6 and 10; 66.7% of those with concurrent or future cardiac allograft dysfunction after detection of molecular ABMR; **Figure 1**) demonstrated subsequent resolution of cardiac allograft dysfunction. Patient 6 achieved resolution without treatment, whereas Patient 10 demonstrated both onset and recovery of graft dysfunction following immunomodulatory therapy. Within the NRI cohort, 4 (40.0%) patients experienced resolution of cardiac allograft dysfunction. There was no significant difference in recovery from cardiac allograft dysfunction between the molecular ABMR and NRI cohorts (p = 0.559).

### Treatment within the Molecular ABMR Cohort

Within the molecular ABMR cohort, 12 (57.1%) episodes were treated across 6 (54.5%) unique HTx patients. Treatment regimens varied and are detailed in **Table 2**. No patients from the NRI cohort were treated after IGTP testing. Despite higher rates of treatment, the molecular ABMR cohort was not associated with an increased risk of infections (OR 0.59; 95% CI, 0.13 - 2.67; p = 0.474).

We also observed that once diagnosed with ABMR, many patients underwent serial testing (**Table 2** and **Figure 1**), yet no patient showed resolution of molecular ABMR regardless of treatment. For example, Patient 1 experienced persistent molecular ABMR despite a corticosteroid pulse and taper, therapeutic plasma exchange, intravenous immunoglobulin, and obinutuzumab, while Patients 4 and 10 demonstrated persistent molecular ABMR and developed subsequent cardiac allograft dysfunction despite treatment for molecular ABMR. In contrast, treatment was deemed unnecessary by the treating physician for Patients 3, 5, 6, 7, and 11, with Patient 3 dying of cancer over 2 years following IGTP-defined molecular ABMR. Ultimately, clinicians discontinued IGTP serial testing, shifting toward clinical assessments combined with evaluations for cardiac allograft dysfunction, DSA, dd-cfDNA, and GEP.

## Discussion

This single-center evaluation of real-world IGTP testing yielded three key findings. First, molecular ABMR detected on IGTP testing was significantly associated with DSA positivity, dd-cfDNA positivity, and the combined pAMR+/DSA+ class post-HTx, but not with pAMR alone. Second, molecular ABMR did not predict the primary composite outcome of cardiac allograft dysfunction, all-cause death, or retransplantation. Third, molecular ABMR did not resolve across all evaluated patients in the molecular ABMR group, including among both treated and untreated patients. Together, these findings provide a longitudinal evaluation of IGTP testing in a for-cause cohort over a median follow-up of 2.7 years per patient.

We found that molecular ABMR was significantly associated with positive DSA and dd-cfDNA. The association between DSA positivity and molecular ABMR has been well described and contributed to the significant difference in timing of IGTP testing between the molecular ABMR and NRI cohorts.^20,24,32^ This finding was expected, as the IGTP assay was originally tailored to detect tissue transcripts expressed in kidney allografts from DSA-positive patients.^33–35^ With the introduction of dd-cfDNA testing for noninvasive cardiac allograft surveillance,^26,36^ a stronger association between molecular ABMR with positive dd-cfDNA than with positive DSA has also been observed.^6,22,37^ This has sparked recent interest in characterizing DSA-negative molecular ABMR patients,^36,38^ who frequently present with positive dd-cfDNA. However, the true prevalence and clinical significance of this subset remain to be fully defined.

Although not associated with pAMR alone, molecular ABMR was significantly associated with the pAMR+/DSA+ class across the post-HTx testing window. Discordance between histologic pAMR and molecular ABMR classifications has been recognized since the early development of the IGTP assay.^19,20,22,24,29^ While molecular ABMR has been evaluated separately in relation to DSA and pAMR,^19,22^ its relationship with the combined pAMR/DSA classes has not been directly assessed before. Our group previously demonstrated that the pAMR+/DSA+ class confers worse overall and cardiac survival.^27^ In the present cohort, while we did not find an association using concurrent testing, we observed a significant association between molecular ABMR and the pAMR+/DSA+ class when expanding the pAMR and DSA testing window to any time post-HTx. Together, these findings suggest that molecular ABMR may capture this high-risk phenotype, potentially capturing ongoing antibody-mediated injury despite a concurrent pAMR-negative biopsy. Notably, pAMR+/DSA+ status itself was not significantly associated with the primary composite outcome in this cohort, likely reflecting both limited sample size and selection bias because clinicians did not order IGTP testing for most pAMR+/DSA+ patients.

We observed that neither molecular ABMR nor the global molecular activity score was significantly associated with worse overall survival or cardiac allograft dysfunction. Our study findings are consistent with the multicenter INTERHEART study, in which molecular TCMR, but not molecular ABMR, was associated with reduced LVEF and increased short-term graft loss.^32,39^ Similarly, Fernandez Valledor et al. did not find a significant association between molecular ABMR and a two-year composite clinical outcome incorporating overall survival, cardiac allograft dysfunction, and subsequent histologic rejection.^19^ In addition, we observed significant differences in IGTP testing indications between the molecular ABMR and NRI cohorts, with abnormal dd-cfDNA more frequently prompting testing in the molecular ABMR cohort and cardiac allograft dysfunction being a common indication in the NRI cohort. Thus, more longitudinal studies are needed to determine whether molecular ABMR identifies alloimmune responses that predict clinical outcomes, including cardiac allograft dysfunction and overall survival.

Despite its potential, we found that the quickly evolving landscape of molecular testing poses a challenge for clinicians managing molecular ABMR. Alam et al. studied this dilemma in a study of discordance between histological and molecular classifications, finding that the majority (81%) of clinical decisions favored histologic classifications.^23^ Similar to our findings, the authors reported that clinicians supported their management decisions by assessing cardiac allograft dysfunction and incorporating DSA, dd-cfDNA, and GEP results, with the authors noting that among discordant cases, cardiac allograft dysfunction occurred exclusively in the NRI cohort. However, our study is the first to describe the clinical ambiguity surrounding longitudinal treatment endpoints for molecular ABMR. Because IGTP testing did not demonstrate resolution of molecular ABMR regardless of treatment, clinicians in our study pragmatically relied on noninvasive measures, including cardiac allograft dysfunction and blood biomarker testing, to guide ongoing management. The majority of molecular ABMR patients remained free from the primary composite outcome.

## Future Directions

Although our study findings provide additional insight into molecular ABMR, they also highlight critical areas for future study. Specifically, longitudinal cohorts with standardized intervals and extended follow-up are needed to determine whether molecular ABMR represents an early stage in the continuum of alloimmune activity, and whether targeted therapies can successfully achieve normalization of abnormal global molecular activity in HTx patients.^18,32,40^ While the INTERHEART and Trifecta-Heart studies, the two largest prospective observational cohorts to date, have reported detailed results from surveillance and for-cause EMBs, their study designs currently limit their ability to describe longitudinal patient management or provide the natural history of molecular ABMR.^32,38,39^ Additionally, focusing on the subset of HTx patients experiencing cardiac allograft dysfunction, given its importance as a surrogate outcome, will be essential to determine what alternative processes contribute to graft dysfunction that is also commonly observed in the NRI cohort.^7,18,19,40^

## Limitations

This was a retrospective, single-center study involving a small cohort of patients, which limits the statistical power. Nevertheless, our findings are consistent with prior literature, and key strengths of this study include its detailed, real-world evaluation of clinical outcomes, the association between molecular ABMR and the pAMR+/DSA+ class, and description of the longitudinal clinical management of molecular ABMR. In addition, as this was an observational study conducted in a for-cause EMB cohort, patients with molecular ABMR often underwent repeated IGTP testing, unlike patients in the NRI cohort. Future prospective natural history studies are therefore needed to compare longitudinal trajectories across molecular ABMR and NRI groups with equal surveillance. Finally, because our analysis examined real-world clinical decisions based on diagnostic reports available at the time of care, emerging molecular injury archetype classifications were not yet available for evaluation.^32^

## Conclusion

In this real-world HTx cohort undergoing for-cause IGTP testing, the majority of patients remained free of the primary composite outcome of cardiac allograft dysfunction, all-cause death, or retransplantation. As molecular ABMR did not resolve among both treated and untreated patients, clinicians relied on clinical assessment, cardiac allograft dysfunction evaluation, DSA status, dd-cfDNA, and GEP testing to guide longitudinal management. However, molecular ABMR may also help identify the high-risk combined pAMR+/DSA+ class, a relationship that warrants further investigation in future studies.

## Author Contributions

JC: investigation, methodology, writing – original draft, writing – review & editing, data curation, formal analysis; FV: formal analysis, writing – review & editing; LL: investigation, writing – review & editing, formal analysis; AK: investigation, writing – review & editing, formal analysis; NW: investigation, formal analysis, writing – review & editing; QMB: investigation, writing – review & editing, data curation, formal analysis; GL: investigation, writing – review & editing, formal analysis; GPM: investigation, writing – review & editing, formal analysis; MAU - investigation, writing – review & editing, data curation, formal analysis; PJK: conceptualization, investigation, methodology, writing – original draft, writing – review & editing, data curation, formal analysis, project administration, supervision, funding acquisition.

## Data Availability

doi:10.17632/gwsxb2vbkn.4

## Acknowledgements and Funding

The authors acknowledge Tammy Hui, BS, from UCSD Health for her contribution to data collection for the manuscript.

The project described was partially supported by the American Heart Association, Grant 26HTRN1673350. The content is solely the responsibility of the authors and does not necessarily represent the official views of the American Heart Association. Dr. Nicholas Wettersten and this work was supported (or supported in part) by Career Development Award Number IK2 CX002105 from the United States (U.S.) Department of Veterans Affairs Clinical Sciences R&D (CSRD) Service. The contents do not represent the view of the U.S. Department of Veterans Affairs or the United States Government.

## Abbreviations

ABMR or AMR: antibody-mediated rejection
CAV: cardiac allograft vasculopathy
dd-cfDNA: donor-derived cell-free DNA DSA, donor-specific antibody
EMB: endomyocardial biopsy
GEP: gene-expression profiling
HTx: heart transplantation
ISHLT: International Society for Heart and Lung Transplantation
IGTP: Intragraft transcriptomic profiling
LVEF: left ventricular ejection fraction
MMDx: Molecular Microscope® Diagnostic System
NRI: no rejection or injury
pAMR: pathologic antibody-mediated rejection
PRA: panel reactive antibodies
TCMR: T cell-mediated rejection
UCSD Health: University of California, San Diego Health

## References

1. Madill-Thomsen KS, Halloran PF. Precision diagnostics in transplanted organs using microarray-assessed gene expression: concepts and technical methods of the Molecular Microscope® Diagnostic System (MMDx). Clin Sci (Lond). 2024;138(11):663–685.

2. Miller DV. Commentary on development of the “molecular microscope (MMDX)” assay for heart transplant biopsy rejection surveillance: SCVP journal club. Cardiovasc Pathol. 2022;60:107449.

3. Nikolova AP, Kobashigawa JA. Donor-specific antibodies in heart transplantation: can we afford the price or is it too steep to pay? Curr Opin Organ Transplant. 2020;25(6):555–562.

4. Valledor AF, Hertz A, Moeller CM, et al. Molecular heterogeneity and prognostic implications of low-grade acute cellular rejection (1R/1A) in heart transplantation. J Card Fail. Published online July 20, 2026. doi:10.1016/j.cardfail.2026.06.028

5. Mehlman Y, Valledor AF, Moeller C, et al. The utilization of molecular microscope in management of heart transplant recipients in the era of noninvasive monitoring. Clin Transplant. 2023;37(12):e15131.

6. Lee DH, Usmani A, Ravichandran V, et al. Relationship between blood and tissue-based rejection-related transcripts in heart transplantation. J Heart Lung Transplant. 2024;43(3):359–368.

7. Loupy A, Duong Van Huyen JP, Hidalgo L, et al. Gene Expression Profiling for the Identification and Classification of Antibody-Mediated Heart Rejection. Circulation. 2017;135(10):917–935.

8. Trujillo H, Huerta A, Alonso R, et al. Eculizumab as salvage treatment for thrombotic microangiopathy after lung transplantation. Clin Transplant. 2024;38(9):e15443.

9. Coppola JA, Shirley DA, Martin E, Probst V, Gupta D. Use of letermovir as secondary prophylaxis in Cytomegalovirus resistant pediatric heart transplant recipients. Clin Transplant. 2025;39(6):e70187.

10. Saianda Duarte M, Campos C, Conceição I. Retransplantation after acquired transthyretin amyloidosis following domino liver transplantation: Outcomes and challenges. Clin Transplant. 2026;40(4):e70526.

11. van Pel R, Cornelissen R, Duininsveld A, et al. The role of navigation bronchoscopy in the workup of lung lesions in lung transplant-eligible patients: A single-center case series. JHLT Open. 2026;13(100614):100614.

12. Gittess D, Al-Ani MA, Stein A, et al. Advancing the frontier of left ventricular assist device outflow graft stenting: Stenting techniques and outcomes in a landmark case series. JHLT Open. 2025;8:100235.

13. Nguyen A, Bouajram R, Brzezinski M, et al. Hydroxocobalamin for the treatment of vasoplegia after lung transplantation: A case series. JHLT Open. 2025;7:100189.

14. Oh KT, Mustehsan MH, Goldstein DJ, Saeed O, Jorde UP, Patel SR. Protocol endomyocardial biopsy beyond 6 months—It is time to move on. Am J Transplant. 2021;21(2):825–829.

15. Kenan A, Kurien AA, Gonzalez M, et al. Neural epidermal growth factor-like 1 protein-positive membranous nephropathy in renal allografts: A series of 6 patients. Am J Transplant. 2025;25(4):860–866.

16. Addison V, Goldberg DS, Vianna R, Martin E, Garcia J. Multivisceral transplantation utilizing hepatitis C virus-viremic donors for hepatitis C virus-negative recipients. Am J Transplant. 2025;25(1):204–208.

17. Berry GJ, Burke MM, Andersen C, et al. The 2013 International Society for Heart and Lung Transplantation Working Formulation for the standardization of nomenclature in the pathologic diagnosis of antibody-mediated rejection in heart transplantation. J Heart Lung Transplant. 2013;32(12):1147–1162.

18. Mansouri P, Kim PJ. The tissue is the issue: Going beyond histopathology in antibody-mediated rejection in heart transplant patients. J Heart Lung Transplant. 2026;45(4):671–673.

19. Fernandez Valledor A, Baranowska J, Hertz A, et al. Beyond donor-specific antibodies: Molecular characterization of antibody-mediated rejection using tissue-based transcriptomics in heart transplantation. J Heart Lung Transplant. Published online August 31, 2026. doi:10.1016/j.healun.2026.08.015

20. Halloran PF, Potena L, Van Huyen JPD, et al. Building a tissue-based molecular diagnostic system in heart transplant rejection: The heart Molecular Microscope Diagnostic (MMDx) System. J Heart Lung Transplant. 2017;36(11):1192–1200.

21. Halloran PF, Madill-Thomsen KS. The Molecular Microscope Diagnostic System: Assessment of rejection and injury in heart transplant biopsies. Transplantation. 2023;107(1):27–44.

22. Madill-Thomsen KS, Hidalgo LG, Mackova M, et al. Defining the relationships among four tests for assessing antibody-mediated rejection in heart transplants in a prospective, observational study. J Heart Lung Transplant. 2025;0(0). doi:10.1016/j.healun.2025.10.024

23. Alam A, Van Zyl J, McKean S, et al. Rejection! Or is it? Correlation among molecular microscope diagnostic system, histopathology and clinical judgement following heart transplantation. Transpl Immunol. 2023;81(101924):101924.

24. Parkes MD, Aliabadi AZ, Cadeiras M, et al. An integrated molecular diagnostic report for heart transplant biopsies using an ensemble of diagnostic algorithms. J Heart Lung Transplant. 2019;38(6):636–646.

25. Madill-Thomsen K, Perkowska-Ptasińska A, Böhmig GA, et al. Discrepancy analysis comparing molecular and histology diagnoses in kidney transplant biopsies. Am J Transplant. 2020;20(5):1341–1350.

26. Kim PJ, Alam AH, Teuteberg JJ, et al. Donor-derived cell-free DNA in antibody-mediated rejection: An analysis of the Surveillance HeartCare Outcomes Registry. JACC Heart Fail. 2026;14(1):102716.

27. Cusi V, Cardenas A, Tada Y, et al. Surveillance donor-specific antibody and pathologic antibody-mediated rejection testing in heart transplant patients in the contemporary era. J Heart Lung Transplant. 2025;44(7):1036–1049.

28. Rodgers N, Gerding B, Cusi V, et al. Comparison of two donor-derived cell-free DNA tests and a blood gene-expression profile test in heart transplantation. Clin Transplant. 2023;37(6):e14984.

29. Alam A, Van Zyl J, Paul Milligan G, Michelle McKean S, Patel R, Anne Hall S. Evolving the surveillance and workup of heart transplant rejection: A real-world analysis of the Molecular Microscope Diagnostic System. Am J Transplant. 2022;22(10):2443–2450.

30. Crespo-Leiro MG, Stypmann J, Schulz U, et al. Clinical usefulness of gene-expression profile to rule out acute rejection after heart transplantation: CARGO II. Eur Heart J. 2016;37(33):2591–2601.

31. Cusi V, Vaida F, Wettersten N, et al. Incidence of acute rejection compared with endomyocardial biopsy complications for heart transplant patients in the contemporary era. Transplantation. 2024;108(5):1220–1227.

32. Halloran PF, Madill-Thomsen K, Aliabadi-Zuckermann AZ, et al. Redefining the molecular rejection states in 3230 heart transplant biopsies: Relationships to parenchymal injury and graft survival. Am J Transplant. 2024;24(8):1414–1426.

33. Hidalgo LG, Sis B, Sellares J, et al. NK cell transcripts and NK cells in kidney biopsies from patients with donor-specific antibodies: evidence for NK cell involvement in antibody-mediated rejection: Transcripts selective for donor-specific antibody. Am J Transplant. 2010;10(8):1812–1822.

34. Sis B, Jhangri GS, Bunnag S, Allanach K, Kaplan B, Halloran PF. Endothelial gene expression in kidney transplants with alloantibody indicates antibody-mediated damage despite lack of C4d staining. Am J Transplant. 2009;9(10):2312–2323.

35. Loupy A, Lefaucheur C, Vernerey D, et al. Molecular microscope strategy to improve risk stratification in early antibody-mediated kidney allograft rejection. J Am Soc Nephrol. 2014;25(10):2267–2277.

36. Fernandez Valledor A, Moeller CM, Oren D, et al. Enhanced detection of antibody-mediated rejection using the tissue-based Molecular Microscope Diagnostic System (MMDx). J Heart Lung Transplant. 2026;45(6):917–930.

37. Valledor AF, Moeller CM, Oren D, et al. Correlation between donor-derived cell-free DNA and tissue gene expression in heart transplant patients undergoing for-cause endomyocardial biopsies. J Heart Lung Transplant. 2025;44(9):1384–1393.

38. Madill-Thomsen KS, Hidalgo LG, Mackova M, et al. Comparing DSA-negative and DSA-positive antibody-mediated rejection in heart transplants: Results from the Trifecta-Heart study. J Heart Lung Transplant. 2026;45(7):1046–1057.

39. Halloran PF, Madill-Thomsen K, Aliabadi-Zuckermann AZ, et al. Many heart transplant biopsies currently diagnosed as no rejection have mild molecular antibody-mediated rejection-related changes. J Heart Lung Transplant. 2022;41(3):334–344.

40. Mengel M, Sis B, Kim D, et al. The molecular phenotype of heart transplant biopsies: relationship to histopathological and clinical variables. Am J Transplant. 2010;10(9):2105–2115.

