## Supplemental Tables and Figures for "Clinical Management and Outcomes of Molecular Antibody-Mediated Rejection Detected by Intragraft Transcriptomic Profiling in Heart Transplant Patients"

| Table S1. Association of pAMR+/DSA+ and pAMR−/DSA+ Classes with Molecular ABMR Across Testing Windows Relative to Index IGTP | | | | |
| --- | --- | --- | --- | --- |
| Testing Window | pAMR+/DSA+ Odds Ratio (95% CI)^a^ | pAMR+/DSA+ *p*-value^a^ | pAMR-/DSA+ Odds Ratio (95% CI)^a^ | pAMR-/DSA+ *p*-value^a^ |
| Concurrent Testing | 11.00 (0.50 - 1725.00) | 0.127 | 3.18 (0.74 - 14.94) | 0.120 |
| Within 1 Year of Index IGTP | 7.00 (0.90 - 70.20) | 0.063 | 3.24 (0.61 - 21.70) | 0.170 |
| Highest pAMR/DSA Class Post-HTx^b^ | 19.93 (2.62 - 275.59) | 0.003 | 4.06 (0.60 - 46.29) | 0.155 |

ABMR, antibody-mediated rejection; CI, confidence interval; DSA, donor-specific antibody; HTx, heart transplantation; IGTP, intragraft transcriptomic profiling; pAMR, pathologic antibody-mediated rejection.

^a^Reference is the pAMR-/DSA- class.

^b^We considered the highest pAMR/DSA class to be pAMR+/DSA+, intermediate classes to be pAMR+/DSA- or pAMR-/DSA+, and the control group to be pAMR-/DSA-.

| Table S2. Characteristics of molecular ABMR patients identified by IGTP testing | | | | | | | | | | | | |
| --- | --- | --- | --- | --- | --- | --- | --- | --- | --- | --- | --- | --- |
| **Patient** | **Age at IGTP testing (years)** | **Recipient sex** | **Recipient race/ethnicity** | **Heart failure type pre-HTx** | **Indication for first IGTP test** | **Concurrent pAMR/DSA class** | **pAMR/DSA (Highest Class Post-HTx)** | **PRA pre-HTx (%)** | **Induction therapy** | **DCD (yes/no)** | **Time from HTx to first IGTP test (years)** | **Follow-up time since first IGTP test (years)** |
| 1 | 73 | male | White | ischemic | DSA | pAMR-/DSA+ | pAMR-/DSA+ | 0 | 0 | yes | 1.2 | 2.9 |
| 2 | 40 | female | White | nonischemic | DSA, dd-cfDNA | pAMR-/DSA+ | pAMR-/DSA+ | - | - | no | 8.6 | 2.6 |
| 3 | 74 | male | White | ischemic | dd-cfDNA | pAMR-/DSA+ | pAMR+/DSA+ | 0 | 0 | no | 7.4 | 2.7 |
| 4 | 57 | male | Black | nonischemic | Prior pAMR, graft dysfunction | pAMR-/DSA- | pAMR+/DSA+ | 0 | anti-thymocyte globulin | no | 4.4 | 3.5 |
| 5 | 76 | female | Hispanic | nonischemic | dd-cfDNA | pAMR-/DSA- | pAMR+/DSA+ | 0 | basiliximab | no | 4.5 | 2.9 |
| 6 | 64 | female | Asian | ischemic | Graft dysfunction | pAMR-/DSA- | pAMR-/DSA- | 3 | 0 | yes | 2.3 | 2.5 |
| 7 | 64 | female | Other | ischemic | dd-cfDNA | pAMR-/DSA- | pAMR+/DSA+ | 0 | 0 | no | 1.9 | 2.7 |
| 8 | 46 | female | White | congenital | DSA, dd-cfDNA | pAMR-/DSA+ | pAMR-/DSA+ | 0 | 0 | yes | 1.8 | 2.4 |
| 9 | 53 | male | Hispanic | nonischemic | dd-cfDNA | pAMR+/DSA+ | pAMR+/DSA+ | 3 | 0 | no | 1.0 | 3.3 |
| 10 | 74 | male | White | nonischemic | dd-cfDNA | pAMR-/DSA+ | pAMR-/DSA+ | 0 | 0 | no | 1.1 | 2.5 |
| 11 | 71 | male | Black | nonischemic | DSA | pAMR-/DSA+ | pAMR+/DSA+ | 0 | 0 | yes | 0.4 | 2.7 |

ABMR, antibody-mediated rejection; DCD, donation after circulatory death; dd-cfDNA, donor-derived cell-free DNA; DSA, donor-specific antibody; HTx, heart transplantation; IGTP, intragraft transcriptomic profiling; pAMR, pathologic antibody-mediated rejection; PRA, panel reactive antibodies.

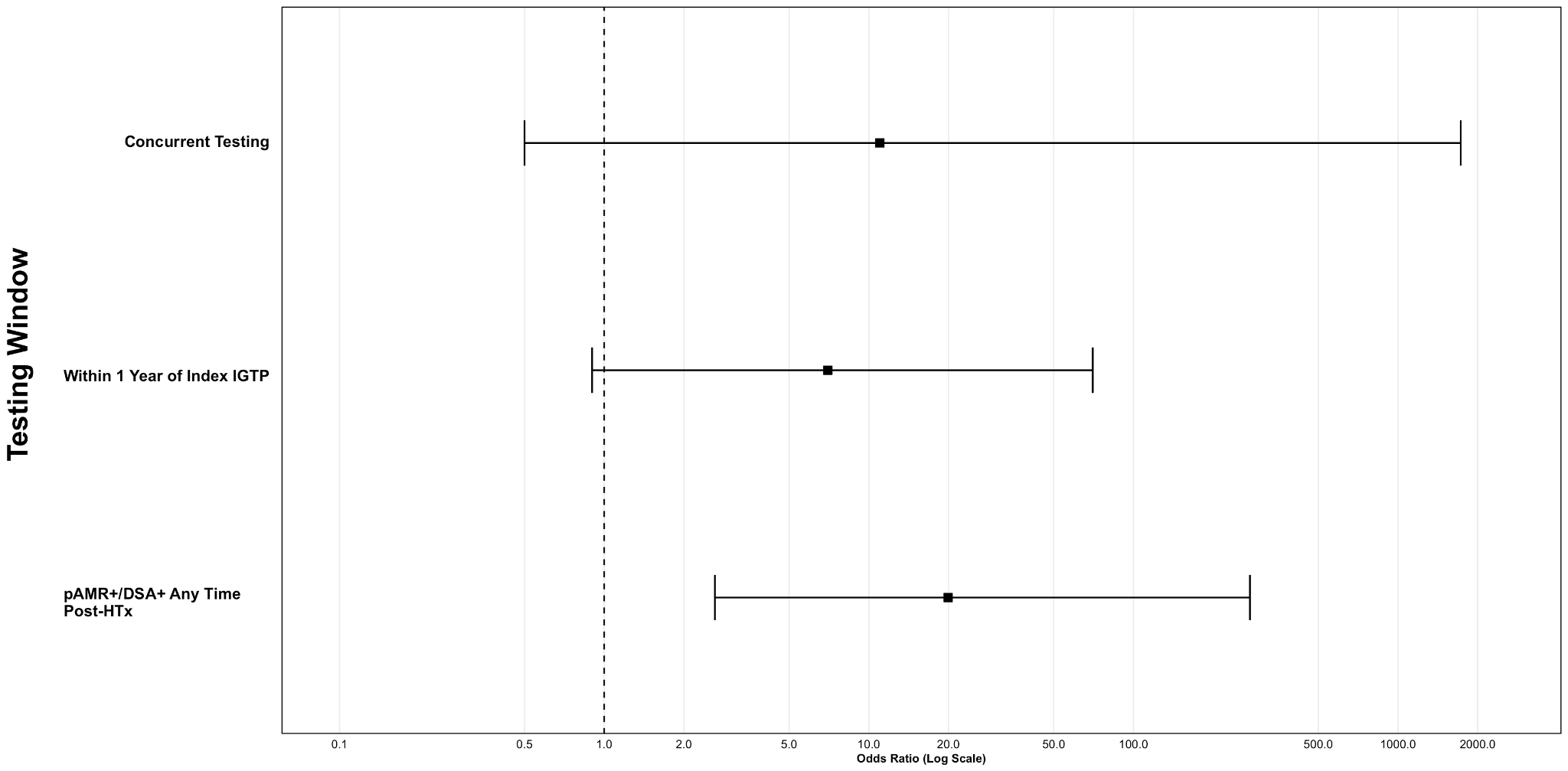

**Figure S1.** Association of pAMR+/DSA+ Class with Molecular ABMR Across Testing Windows Relative to Index IGTP. Concurrent testing showed no significant association between the pAMR+/DSA+ class and molecular ABMR (*p* = 0.127). When expanding the assessment window to include pAMR/DSA tests within 1 year of index IGTP, there was a trend toward a positive association between the pAMR+/DSA+ class and molecular ABMR (*p* = 0.063). When evaluating all pAMR and DSA results at any time post-HTx, the pAMR+/DSA+ class showed a significant association with molecular ABMR status (*p* = 0.003). ABMR, antibody-mediated rejection; DSA, donor specific antibody; HTx, heart transplantation; IGTP, intragraft transcriptomic profiling; pAMR, pathologic antibody-mediated rejection.

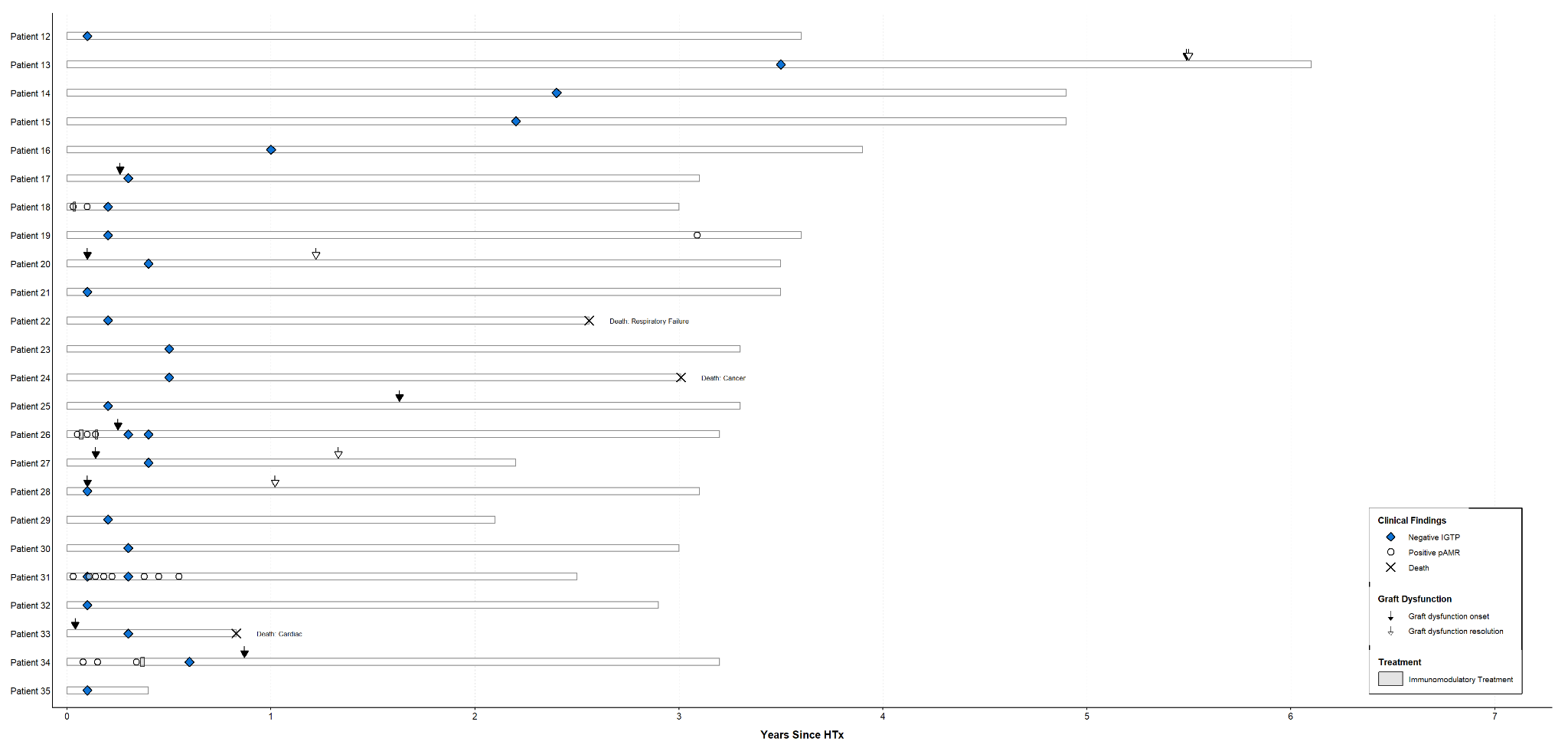

**Figure S2. Swimmer Plot of 24 Molecular NRI Patients Identified by IGTP Testing**

Cardiac allograft dysfunction (LVEF < 50%) occurred in 9 patients concurrently with or during follow-up after initial IGTP testing. Allograft dysfunction subsequently resolved in 4 of these patients (Patients 13, 20, 27, and 28). Three patients died during follow-up (Patients 22, 24, and 33). Three patients (Patients 18, 26, and 34) received immunomodulatory treatment for positive pAMR. Horizontal bars represent individual patient follow-up durations, with symbols denoting treatment episodes, clinical events, and cardiac allograft dysfunction.

Abbreviations: IGTP, intragraft transcriptomic profiling; LVEF, left ventricular ejection fraction; pAMR, pathologic antibody-mediated rejection; NRI, no rejection or injury.
